# Longitudinal Cardiovascular Health Across the Spectrum of Hypertensive Disorders of Pregnancy in a US Prospective Cohort: The nuMoM2b Heart Health Study

**DOI:** 10.64898/2026.12.17.26370819

**Authors:** Aishwarya Vijay, Mansi Garneni, Xiaoning Huang, Lynn M Yee, David M Haas, Monica Sosa, Nathan Vandergrift, Gina S Wei, Zainab Mahmoud, Mark D Huffman, Philip Greenland

## Abstract

**Background:** Hypertensive disorders of pregnancy (HDP) increase cardiovascular disease risk, but differences in cardiovascular health across HDP subtypes are not well characterized.

**Methods:** This is a secondary data analysis of a prospective cohort study of nulliparous study participants with Life’s Essential 8 (LE8) scores in the first trimester of pregnancy and again at 2-7 years postpartum. Inclusion required classifiable HDP status and ≥6 matching LE8 components at both visits; intrapartum/postpartum hypertension was excluded. Overall and component LE8 scores and within-participant changes between first trimester and postpartum (paired t-tests) were compared across HDP subtypes. Linear regression estimated sociodemographic-adjusted associations between HDP subtype and LE8.

**Results:** Of 3,500 participants, 635 (18.1%) had HDP. Compared with no HDP, adjusted first-trimester LE8 was lower with gestational hypertension (β, −5.5 [95% CI, - 7.4 to −3.6]), chronic hypertension (−15.8 [-19.6 to −12.0]), and preeclampsia with severe features (−5.1 [-7.7 to −2.6]), but not preeclampsia without severe features (−3.9 [-8.1 to 0.3]). At postpartum follow-up (median 3.1 years), all HDP subtypes had lower adjusted LE8 (β, −5.2 to −16.4) compared to no HDP. Overall LE8 (+0.8 to −2.1 points) changed little from pregnancy to postpartum, but change was not consistent across all components. Physical activity (+4.6 to +19.8) and nicotine exposure (+4.7 to +8.9) scores improved; BMI (−2.8 to −5.9), blood pressure (−3.5 to −10.4), and lipid (−7.8 to − 14.6) scores worsened.

**Conclusions:** Differences in cardiovascular health across HDP subtypes are present by early pregnancy and persist years after delivery, and the overall LE8 score alone may not capture postpartum deterioration of cardiovascular health.

**CLINICAL PERSPECTIVE:** *What Is New?:*

- In a US cohort of 3,500 individuals followed from their first pregnancy, Life’s Essential 8 scores were lower in the first trimester among those with chronic hypertension and those who developed gestational hypertension or preeclampsia with severe features, compared with those without hypertensive disorders of pregnancy, and remained lower 2 to 7 years after delivery.
- Overall Life’s Essential 8 scores changed little after delivery, but individual component scores changed in opposing directions: physical activity and nicotine exposure scores improved, while BMI, blood pressure, and lipid scores declined, with the greatest declines in blood pressure and lipid scores after preeclampsia with severe features.

*What Are the Clinical Implications?:*

- Lower cardiovascular health among people who develop hypertensive disorders of pregnancy is evident by early pregnancy, underscoring the importance of preconception cardiovascular health.
- Because the composite score can mask worsening of individual components, pregnancy and postpartum care of hypertensive disorders of pregnancy should assess all cardiovascular health components individually to personalize cardiovascular risk factor management

## INTRODUCTION

Hypertensive disorders of pregnancy (HDP) affect approximately 16% of delivery hospitalizations in the United States, including those with chronic hypertension.^1^ Individuals who develop any form of HDP have a 2- to 4-fold higher risk of premature cardiovascular disease (CVD), with excess risk emerging as early as 1 year postpartum compared with people who experience normotensive pregnancies.^2,3^ Importantly, HDP comprise a heterogeneous spectrum of disorders, including gestational hypertension, preeclampsia, chronic hypertension with or without superimposed preeclampsia, and eclampsia, with differences in underlying pathophysiology and long-term cardiovascular risk.^4,5,14^ Despite this heterogeneity, longitudinal changes in cardiovascular health after HDP remain poorly characterized across subtypes; past work linking HDP to later CVD, postpartum risk factors, and lower early-pregnancy cardiovascular health have largely considered HDP collectively or focused on preeclampsia.^6–8^

The American Heart Association’s Life’s Essential 8 (LE8) provides a validated, quantitative measure of cardiovascular health integrating 4 health behaviors (diet, physical activity, nicotine exposure, and sleep) and 4 health factors (body mass index [BMI], blood lipids, blood glucose, and blood pressure) and is strongly associated with future CVD risk.^9,10^ Prior studies have characterized LE8 during pregnancy and linked lower pregnancy scores with incident cardiometabolic disease in the years after delivery,^11,12^ but differences in cardiovascular health by HDP subtype, both in pregnancy and after delivery, and in its change between these periods, have been less studied. Examining longitudinal changes in LE8 from pregnancy to the postpartum years may provide insight beyond the presence or absence of HDP alone, particularly by identifying which components of cardiovascular health deteriorate or improve after pregnancy.^11,12^ Understanding how changes in cardiovascular health differ by HDP phenotype may identify specific, modifiable contributors to persistent cardiovascular risk.

Therefore, using longitudinal data from the Nulliparous Pregnancy Outcomes Study: Monitoring Mothers-to-Be (nuMoM2b) and its follow-up Heart Health Study (HHS), the objectives of this study were to (1) compare overall and component-level LE8 scores in the first trimester and 2 to 7 years after first birth by HDP subtype, and (2) assess within-participant changes in these scores over time, in comparison with people with normotensive pregnancies.^13^

## METHODS

### Study Design and Setting

This was a secondary analysis of deidentified data from the nuMoM2b and nuMoM2b-HHS prospective cohort studies. Full details of the study protocols have been described.^13,14^ Briefly, 10,038 nulliparous individuals with singleton pregnancies (6 to 13 weeks’ gestation) were enrolled at 8 US centers between 2010 and 2013. Participants who completed nuMoM2b with delivery information, agreed to future contact, and were at least 18 years old were eligible for the nuMoM2b-HHS;^13^ of these, 4,508 were re-enrolled in the nuMoM2b-HHS, which included an in-person HHS visit 2 to 7 years after they gave birth.

The nuMoM2b and nuMoM2b-HHS protocols were approved by the institutional review board at each participating site, and all participants provided informed consent. This secondary analysis used deidentified data obtained under a data use agreement and did not constitute human subjects research; therefore, additional institutional review board review was not required. This report follows the Strengthening the Reporting of Observational Studies in Epidemiology (STROBE) reporting guidelines.

### Data Availability

The nuMoM2b and nuMoM2b Heart Health Study data are available from the study’s data coordinating center, RTI International, to qualified researchers upon reasonable request and execution of a data use agreement. Analytic code is available from the corresponding author upon reasonable request.

### Study Participants

Participants were eligible for this analysis if they had pregnancy outcome data with a classifiable HDP subtype or no HDP, attended the HHS visit, and had data for the same ≥6 of 8 LE8 components at both the first trimester and HHS visits. Participants with new-onset intrapartum or postpartum hypertension were excluded because these diagnoses could not be classified into the antepartum HDP subtypes examined in this study. New-onset intrapartum hypertension referred to development of high blood pressure during labor and delivery in a previously normotensive person, while postpartum hypertension was defined as high blood pressure after birth. An a priori sample size calculation was not performed; the analytic sample was determined by the availability of longitudinal LE8 data among eligible nuMoM2b participants.

### Measures

#### Hypertensive Disorders of Pregnancy Classification

HDP subtypes were classified according to American College of Obstetricians and Gynecologists (ACOG) definitions and diagnostic criteria, as applied in nuMoM2b (Table S1).^14^ Diagnoses included gestational hypertension, preeclampsia without severe features, preeclampsia with severe features, eclampsia, superimposed preeclampsia (preeclampsia developing in an individual with chronic hypertension), and chronic hypertension without superimposed preeclampsia. Participants were therefore categorized into no HDP or four HDP phenotype groups: gestational hypertension, preeclampsia without severe features, preeclampsia with severe features (including eclampsia), or chronic hypertension with or without superimposed preeclampsia. HDP subtypes were determined by medical record abstraction by trained research personnel.

#### Outcomes

Cardiovascular health was assessed using the American Heart Association’s LE8, comprising four health behaviors (diet, physical activity, nicotine exposure, and sleep) and four health factors (BMI, blood lipids, blood glucose, and blood pressure). Each component was scored from 0 to 100 according to established LE8 criteria, with higher scores indicating better cardiovascular health.^10^ Component definitions and scoring were adapted from the standard LE8 algorithm to the data available in nuMoM2b, consistent with prior nuMoM2b analyses, and are detailed in **Table S2**.^15^ Adaptations included nicotine exposure scored by smoking status alone, diet scored by Healthy Eating Index-2010 population percentiles, and glucose scored without hemoglobin A1c categories for participants with diabetes. Lipids (non–high-density lipoprotein [non-HDL] cholesterol) and glucose were measured in non-fasting samples at the first trimester visit and in fasting samples at the postpartum HHS visit; non-HDL cholesterol is minimally affected by fasting status.^10^ Physical activity component scoring is detailed in **Data S1**.^16^

LE8 scores were calculated at two time points: the first-trimester visit (6 to 13 weeks’ gestation) and the HHS visit, which occurred 2 to 7 years postpartum. At each time point, consistent with the LE8 algorithm, the overall LE8 score was calculated as the unweighted average of available component scores;^10^ components with missing data were omitted from the calculation. Overall LE8 scores were also categorized as low (0-49), moderate (50-79), or high (80-100) cardiovascular health.^10^ Changes in component and overall LE8 scores were calculated between the two visits.

#### Other Variables of Interest

Variables assessed at study enrollment (first-trimester visit) included maternal age, self-identified race/ethnicity, education level, insurance status, household income, smoking status, BMI, depression screening score, and pre-gestational diabetes; race and ethnicity, education, insurance, household income, smoking status, and pregestational diabetes were categorical. Variables assessed after the index pregnancy, and reported descriptively because they describe the cohort, included gestational age at delivery, BMI at the HHS visit, and time from end of index pregnancy to the HHS visit; gestational age at delivery and BMI at the HHS visit were not included as model covariates. Variables were selected and classified consistent with prior analyses of the nuMoM2b and nuMoM2b HHS cohorts.^17–19^

#### Statistical Analysis

All statistical analyses were performed using Python (version 3.13, 2024) within the Google Colab environment (Mountain View, CA).

#### Descriptive and Longitudinal Analysis

Participant characteristics were summarized overall and according to five HDP phenotypes (no HDP and four HDP subtypes). Continuous variables were summarized as mean (SD) or median [IQR], and categorical variables as n (%). Differences across HDP phenotype groups were tested using one-way ANOVA for continuous variables summarized as mean (SD), the Kruskal-Wallis test for continuous variables summarized as median [IQR], and the chi-square test for categorical variables. Component-level and overall LE8 scores were summarized at the first trimester and HHS visits. Overall LE8 scores and within-participant changes were approximately symmetrically distributed; given this and the large sample size, scores were summarized as means and compared using parametric tests. Within-participant changes between time points were evaluated overall and by HDP phenotype group using paired t-tests and are reported as mean changes with 95% confidence intervals (CIs). Unadjusted differences in overall and component-level LE8 scores across HDP subtypes were evaluated separately at each assessment using one-way ANOVA to test for overall differences across the five HDP phenotype groups. Differences in within-participant change by HDP phenotypes were compared using one-way ANOVA, with change in score (HHS visit minus first-trimester visit) for each LE8 component treated as the outcome and HDP phenotype as the grouping variable. Two-sided *P* values <0.05 were considered statistically significant. A complete case analysis was performed.

#### Regression Analysis

Covariates were selected *a priori* based on prior literature and their plausible relationships with HDP phenotype and cardiovascular health.^17,20^ Model 1 adjusted for maternal age and race and ethnicity. Race and ethnicity were included as social constructs that reflect exposure to structural racism and differential access to care, which are associated with both HDP and cardiovascular health, rather than as biological variables.^15^ Model 2 additionally adjusted for socioeconomic factors (maternal education level, health insurance status, and household income), which are associated with both HDP risk and cardiovascular health and may therefore confound their association.^18,19^ For the longitudinal LE8 analysis, time from end of index pregnancy to the HHS follow-up visit was additionally included. The longitudinal LE8 analysis further included Model 3, which adjusts for first-trimester LE8 score in addition to Model 2 covariates. Variables likely to lie downstream of HDP or directly comprise LE8 were not included to minimize potential overadjustment. Standard errors were clustered at the study site level to account for within-site correlation of observations. At each time point, all models were fit in the same sample of participants with complete data on Model 2 covariates, so that differences in estimates across models reflect covariate adjustment rather than changes in sample composition. Results are reported as β coefficients with 95% CIs.

#### Missing Data

For calculation of LE8 scores, participants were required to have data for the same ≥6 of 8 LE8 components at both the first trimester and HHS follow-up visit assessments. Overall LE8 scores were calculated as the mean of available component scores, with missing components omitted from the calculation. A sensitivity analysis of change in overall LE8 and component scores was performed among participants with data on all 8 components at both assessments. For the regression models, missing covariate data were handled using complete case analysis. Participants missing any covariate included in each model were excluded from that model’s analysis. To assess potential selection bias, baseline characteristics, HDP subtype, and first-trimester LE8 scores were compared between included and excluded participants (**Table S5**).

## RESULTS

### Participant Characteristics

Of 10,038 participants enrolled in nuMoM2b, 1,166 had no pregnancy outcome data, 746 had new-onset intrapartum or postpartum hypertension, and 471 had missing HDP classification, leaving 7,655 participants with a classified HDP subtype or no HDP (Figure 1). Of these, 3,779 did not attend the HHS visit and 376 had fewer than 6 of the same 8 LE8 components available at both visits, yielding a final analytic cohort of 3,500 participants.

**Figure 1.**
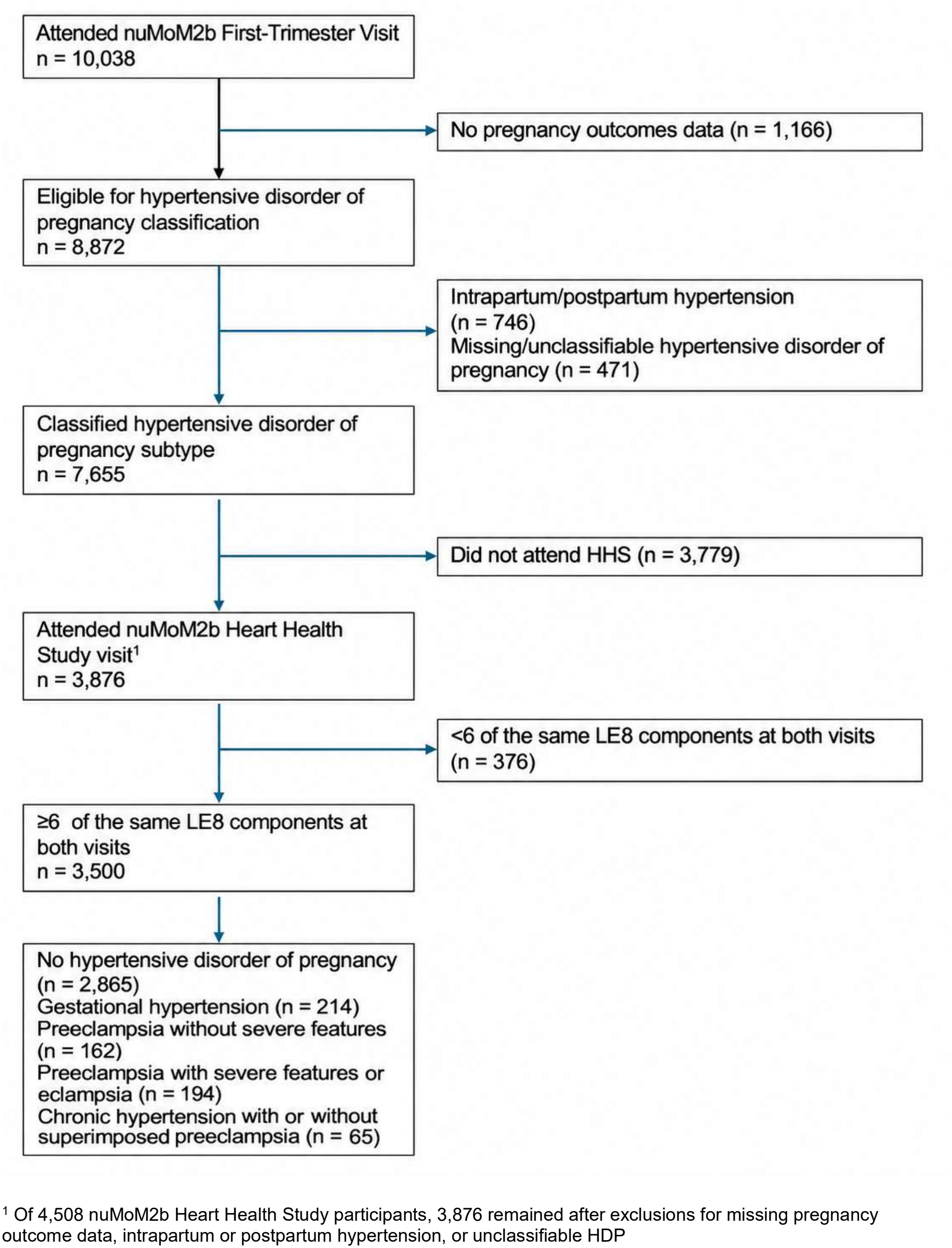
Participant flow diagram for analytic cohort. ^1^ Of 4,508 nuMoM2b Heart Health Study participants, 3,876 remained after exclusions for missing pregnancy outcome data, intrapartum or postpartum hypertension, or unclassifiable HDP

Of 3,500 participants, 635 (18.1%) had HDP, and gestational hypertension was the most common subtype (n=214; 6.1%) (**Table 1**). Overall mean age at enrollment was 27.1 (SD 5.5) years. Compared with participants without HDP, those with any HDP had higher first-trimester BMI and blood pressure, and the chronic hypertension group had the highest mean BMI (35.1 [SD 8.4] kg/m²). Median time from delivery to the HHS visit was 3.1 years (IQR 2.5-3.7). Compared with excluded participants, included participants had a similar distribution of HDP subtypes, age, and gestational age at delivery, but higher first-trimester LE8 scores (77.7 vs 74.0-76.5; P<0.001); excluded participants were more often Hispanic (18.5%-20.7% vs 16.5%; P=0.021) (Table S5).

**Table 1.** Characteristics of participants included in analysis (n = 3,500), by HDP phenotype group.

|  |  | **Overall<br>(n = 3,500)** | **No HDP<br>(n = 2,865)** | **Gestational hypertension<br>(n = 214)** | **Preeclampsia without severe features<br>(n = 162)** | **Preeclampsia with severe features<sup>1</sup><br>(n = 194)** | **Chronic hypertension with or without superimposed preeclampsia<br>(n = 65)** | **P value<sup>2</sup>** |
|---|---|---|---|---|---|---|---|---|
| **Age, years, mean (SD)<sup>3</sup>** |  | 27.1 (5.5) | 27.0 (5.5) | 27.7 (5.4) | 26.5 (5.5) | 27.1 (6.0) | 29.0 (5.8) | 0.017 |
| **Race<sup>4</sup>, n (%)** | Asian | 102 (2.9) | 87 (3.0) | 8 (3.7) | 3 (1.9) | 3 (1.5) | 1 (1.5) | <0.001 |
|  | Black | 379 (10.8) | 274 (9.6) | 26 (12.1) | 23 (14.2) | 38 (19.6) | 18 (27.7) |  |
|  | White | 2292 (65.5) | 1884 (65.8) | 161 (75.2) | 100 (61.7) | 111 (57.2) | 36 (55.4) |  |
|  | Other | 151 (4.3) | 115 (4.0) | 8 (3.7) | 9 (5.6) | 17 (8.8) | 2 (3.1) |  |
| **Ethnicity<sup>4</sup>, n (%)** | Hispanic | 576 (16.5) | 505 (17.6) | 11 (5.1) | 27 (16.7) | 25 (12.9) | 8 (12.3) | <0.001 |
|  | Non-Hispanic | 2924 (83.5) | 2360 (82.4) | 203 (94.9) | 135 (83.3) | 169 (87.1) | 57 (87.7) |  |
| **Type of health insurance, n (%)** | None | 16 (0.5) | 14 (0.5) | 0 (0.0) | 1 (0.6) | 1 (0.5) | 0 (0.0) | 0.002 |
|  | Other/Self-Pay | 119 (3.4) | 97 (3.4) | 6 (2.8) | 6 (3.7) | 8 (4.1) | 2 (3.1) |  |
|  | Private | 2477 (70.8) | 2046 (71.4) | 172 (80.4) | 104 (64.2) | 114 (58.8) | 41 (63.1) |  |
|  | Public | 888 (25.4) | 708 (24.7) | 36 (16.8) | 51 (31.5) | 71 (36.6) | 22 (33.8) |  |
| **Highest level of maternal education achieved, n (%)** | Less than high school | 215 (6.1) | 170 (5.9) | 9 (4.2) | 12 (7.4) | 21 (10.8) | 3 (4.6) | <0.001 |
|  | High school / GED | 391 (11.2) | 309 (10.8) | 22 (10.3) | 25 (15.4) | 25 (12.9) | 10 (15.4) |  |
|  | Some college | 705 (20.1) | 561 (19.6) | 38 (17.8) | 31 (19.1) | 58 (29.9) | 17 (26.2) |  |
|  | Associate/Technical degree | 414 (11.8) | 331 (11.6) | 31 (14.5) | 22 (13.6) | 22 (11.3) | 8 (12.3) |  |
|  | Bachelor's degree or higher | 1775 (50.7) | 1494 (52.1) | 114 (53.3) | 72 (44.4) | 68 (35.1) | 27 (41.5) |  |
| **Household income, n (%)** | <\$20,000 | 451 (12.9) | 360 (12.6) | 22 (10.3) | 26 (16.0) | 33 (17.0) | 12 (18.5) | 0.003 |
|  | \$20,000-<\$50,000 | 752 (21.5) | 622 (21.7) | 36 (16.8) | 42 (25.9) | 46 (23.7) | 8 (12.3) |  |
|  | \$50,000-<\$100,000 | 1,123 (32.1) | 906 (31.6) | 89 (41.6) | 42 (25.9) | 60 (30.9) | 24 (36.9) |  |
|  | \$100,000+ | 1,104 (31.5) | 920 (32.1) | 63 (29.4) | 49 (30.2) | 51 (26.3) | 20 (30.8) |  |
| **Pregestational diabetes, n (%)** |  | 42 (1.2) | 18 (0.6) | 4 (1.9) | 2 (1.2) | 11 (5.7) | 7 (10.8) | <0.001 |
| **BMI at first-trimester visit, kg/m<sup>2</sup>, mean (SD)** |  | 26.4 (6.4) | 25.6 (5.7) | 29.2 (7.1) | 28.9 (7.5) | 30.2 (8.2) | 35.1 (8.4) | <0.001 |
| **Current smoker at first-trimester visit, n (%)** |  | 526 (15.0) | 403 (14.1) | 35 (16.4) | 25 (15.4) | 42 (21.6) | 21 (32.3) | 0.002 |
| **Systolic blood pressure at first trimester visit, mmHg, mean (SD)** |  | 109.3 (10.6) | 108.1 (10.1) | 113.7 (10.3) | 111.8 (10.5) | 115.7 (12.2) | 121.4 (11.1) | <0.001 |
| **Diastolic blood pressure at first trimester visit, mmHg, mean (SD)** |  | 67.3 (8.4) | 66.5 (7.9) | 70.6 (8.4) | 69.6 (8.7) | 71.2 (9.9) | 75.8 (9.1) | <0.001 |
| **Minutes of moderate to vigorous physical activity at first-trimester visit, moderate + 2 × vigorous (min/week), median [IQR]** |  | 90.0 [0.0,240.0] | 90.0 [0.0,240.0] | 90.0 [0.0,210.0] | 77.5 [0.0,181.2] | 60.0 [0.0,210.0] | 90.0 [0.0,130.0] | 0.269 |
| **Edinburgh postnatal depression score at first trimester visit, median [IQR]<sup>5</sup>** |  | 5.0 [3.0,8.0] | 5.0 [3.0,8.0] | 5.0 [2.0,7.2] | 5.0 [3.0,8.0] | 6.0 [3.0,8.0] | 6.0 [3.0,8.0] | 0.283 |
| **Gestational age at delivery, weeks, mean (SD)<sup>6</sup>** |  | 39.2 (2.2) | 39.4 (2.1) | 39.2 (2.1) | 38.9 (1.9) | 36.9 (3.2) | 38.8 (1.6) | <0.001 |
| **Time from end of index pregnancy to HHS visit, years, median [IQR]** |  | 3.1 [2.5,3.7] | 3.1 [2.5,3.7] | 3.0 [2.5,3.6] | 3.2 [2.5,3.8] | 3.0 [2.5,3.6] | 2.8 [2.3,3.6] | 0.074 |
| **BMI at HHS visit, kg/m<sup>2</sup>, mean (SD)<sup>6</sup>** |  | 27.7 (7.6) | 26.9 (7.1) | 30.4 (8.1) | 30.4 (8.0) | 31.6 (9.3) | 35.9 (9.4) | <0.001 |

<sup>1</sup> Includes preeclampsia with severe features or eclampsia.
<sup>2</sup> P values compare five HDP phenotypes and were calculated using one-way ANOVA for continuous variables summarized as mean (SD), Kruskal–Wallis tests for continuous variables summarized as median [IQR], and chi-square tests for categorical variables.
<sup>3</sup> Age at time of enrollment (first trimester visit)
<sup>4</sup> Race categories include non-Hispanic participants only; Hispanic participants of any race are reported under Ethnicity.
<sup>5</sup> Edinburgh Postnatal Depression Scale (EPDS): 10-item self-report questionnaire, each item scored 0–3; total scores range from 0 to 30, with higher scores indicating more depressive symptoms
<sup>6</sup> Gestational age at delivery and BMI at the HHS visit were assessed after the index pregnancy and are presented descriptively; neither was included as a model covariate.
HDP indicates hypertensive disorders of pregnancy; and HHS, Heart Health Study.

### Cardiovascular Health Across HDP Subtypes

Overall LE8 scores at both timepoints were highest among participants without HDP and lowest with the chronic hypertension phenotype (Table S6). At the HHS visit, 55.5% of participants without HDP had high cardiovascular health (LE8 ≥80), compared with 27.3% of those with preeclampsia with severe features and 4.6% of those with chronic hypertension with or without superimposed preeclampsia (Figure 2).

**Figure 2.**
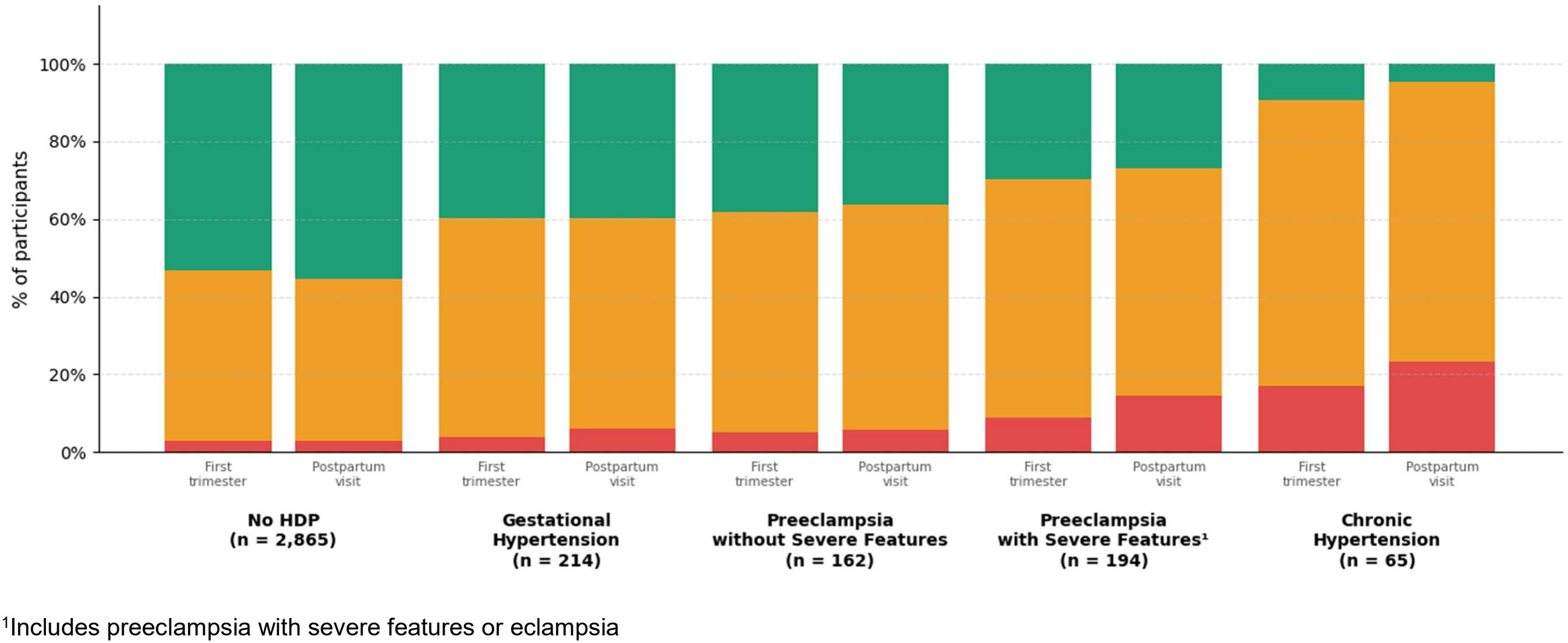
Distribution of LE8 cardiovascular health categories at the first-trimester visit and the 2- to 7-year postpartum (HHS) visit, by HDP phenotype group. ^1^Includes preeclampsia with severe features or eclampsia LE8 cardiovascular health categories follow American Heart Association definitions. Red represents low (score 0–49), yellow represents moderate (50–79), and green represents high (80–100).

These differences persisted after adjustment in Models 1 and 2 (**Table 2**). In the first trimester, compared with those without HDP, adjusted (Model 2) LE8 was 5.5 points lower with gestational hypertension (95% CI 3.6-7.4), 5.1 points lower with preeclampsia with severe features (95% CI 2.6-7.7), and 15.8 points lower with chronic hypertension (95% CI 12.0-19.6); the difference for preeclampsia without severe features was smaller and not statistically significant (3.9 points; 95% CI −0.3 to 8.1). Similarly, in Model 2 at the HHS visit 2-7 (median 3.1) years postpartum, all four subtypes had significantly lower adjusted scores compared with no HDP, ranging from 5.2 points lower with gestational hypertension to 16.4 points lower with chronic hypertension. After additional adjustment for first-trimester LE8 (Model 3), postpartum LE8 remained significantly lower in all HDP subtypes compared with those without HDP, except for gestational hypertension (2.3 points; 95% CI −0.3 to 4.8) (**Table 2**).

**Table 2.**
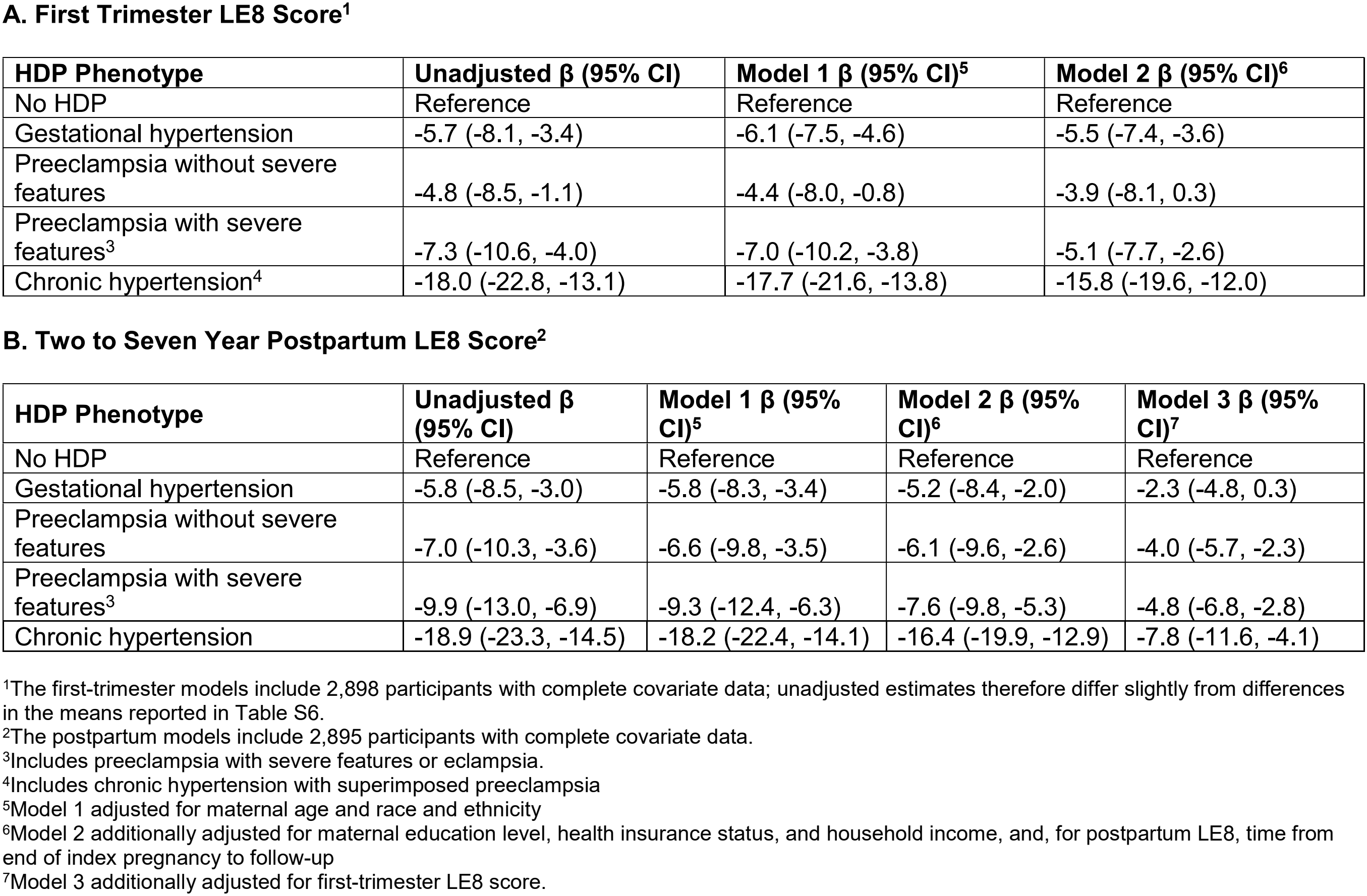
Association Between Hypertensive Disorder of Pregnancy Phenotype and Life’s Essential 8 Cardiovascular Health in the First Trimester and 2-7 Years Postpartum.

| **A. First Trimester LE8 Score<sup>1</sup>** |  |  |  |  |
| **HDP Phenotype** | **Unadjusted β (95% CI)** | **Model 1 β (95% CI)<sup>5</sup>** | **Model 2 β (95% CI)<sup>6</sup>** |  |
|---|---|---|---|---|
| No HDP | Reference | Reference | Reference |  |
| Gestational hypertension | -5.7 (-8.1, -3.4) | -6.1 (-7.5, -4.6) | -5.5 (-7.4, -3.6) |  |
| Preeclampsia without severe features | -4.8 (-8.5, -1.1) | -4.4 (-8.0, -0.8) | -3.9 (-8.1, 0.3) |  |
| Preeclampsia with severe features<sup>3</sup> | -7.3 (-10.6, -4.0) | -7.0 (-10.2, -3.8) | -5.1 (-7.7, -2.6) |  |
| Chronic hypertension<sup>4</sup> | -18.0 (-22.8, -13.1) | -17.7 (-21.6, -13.8) | -15.8 (-19.6, -12.0) |  |
| **B. Two to Seven Year Postpartum LE8 Score<sup>2</sup>** |  |  |  |  |
| **HDP Phenotype** | **Unadjusted β (95% CI)** | **Model 1 β (95% CI)<sup>5</sup>** | **Model 2 β (95% CI)<sup>6</sup>** | **Model 3 β (95% CI)<sup>7</sup>** |
| No HDP | Reference | Reference | Reference | Reference |
| Gestational hypertension | -5.8 (-8.5, -3.0) | -5.8 (-8.3, -3.4) | -5.2 (-8.4, -2.0) | -2.3 (-4.8, 0.3) |
| Preeclampsia without severe features | -7.0 (-10.3, -3.6) | -6.6 (-9.8, -3.5) | -6.1 (-9.6, -2.6) | -4.0 (-5.7, -2.3) |
| Preeclampsia with severe features<sup>3</sup> | -9.9 (-13.0, -6.9) | -9.3 (-12.4, -6.3) | -7.6 (-9.8, -5.3) | -4.8 (-6.8, -2.8) |
| Chronic hypertension | -18.9 (-23.3, -14.5) | -18.2 (-22.4, -14.1) | -16.4 (-19.9, -12.9) | -7.8 (-11.6, -4.1) |

<sup>1</sup>The first-trimester models include 2,898 participants with complete covariate data; unadjusted estimates therefore differ slightly from differences in the means reported in Table S6.
<sup>2</sup>The postpartum models include 2,895 participants with complete covariate data.
<sup>3</sup>Includes preeclampsia with severe features or eclampsia.
<sup>4</sup>Includes chronic hypertension with superimposed preeclampsia
<sup>5</sup>Model 1 adjusted for maternal age and race and ethnicity
<sup>6</sup>Model 2 additionally adjusted for maternal education level, health insurance status, and household income, and, for postpartum LE8, time from end of index pregnancy to follow-up
<sup>7</sup>Model 3 additionally adjusted for first-trimester LE8 score.

At the component level, BMI and blood pressure showed the largest differences across groups at both visits (**Table S6**). In the first trimester, BMI scores were 78.1 among participants without HDP, 56.4 with preeclampsia with severe features, and 35.2 with chronic hypertension; blood pressure scores were 92.7, 78.5, and 54.2, respectively. At the HHS visit, BMI scores were 72.3, 51.1, and 32.5, and blood pressure scores were 89.2, 68.3, and 49.1, respectively.

### Change in Cardiovascular Health From the First Trimester to Postpartum

Within-participant change in overall LE8 from the first-trimester visit to the HHS visit ranged from +0.8 points (95% CI −0.8 to 2.3) among those who had gestational hypertension to −2.1 points (95% CI −3.9 to −0.2) among those who had preeclampsia with severe features (**Table 3**). Change differed modestly across groups (P=0.010), with a significant decline only after preeclampsia with severe features.

**Table 3.** Longitudinal Change in Life’s Essential 8 cardiovascular health from the first trimester to 2-7 years postpartum, by HDP phenotype.

| **LE8 measure** | **No HDP, Change<sup>1</sup> (95% CI)** | **Gestational hypertension, Change (95% CI)** | **Preeclampsia without severe features, Change (95% CI)** | **Preeclampsia with severe features<sup>2</sup>, Change (95% CI)** | **Chronic hypertension<sup>3</sup>, Change (95% CI)** | **P value** |
|---|---|---|---|---|---|---|
| **Overall LE8** | +0.4 (-0.1, 0.8) | +0.8 (-0.8, 2.3) | -1.7 (-3.6, 0.2) | -2.1 (-3.9, -0.2) | -1.6 (-5.2, 2.0) | 0.010 |
| **Physical activity** | +9.6 (7.7, 11.5) | +19.8 (13.6, 25.9) | +9.8 (1.6, 18.1) | +9.6 (1.5, 17.7) | +4.6 (-7.2, 16.3) | 0.087 |
| **Nicotine exposure** | +7.9 (6.9, 8.9) | +8.9 (5.4, 12.4) | +4.7 (0.4, 9.0) | +5.4 (1.3, 9.6) | +6.9 (-2.4, 16.3) | 0.417 |
| **BMI** | -5.8 (-6.5, -5.1) | -3.8 (-6.5, -1.2) | -5.9 (-8.6, -3.2) | -5.6 (-8.4, -2.7) | -2.8 (-7.6, 2.1) | 0.481 |
| **Blood pressure** | -3.5 (-4.4, -2.6) | -5.6 (-9.9, -1.3) | -8.7 (-13.5, -3.9) | -10.4 (-15.9, -5.0) | -5.1 (-14.2, 4.1) | 0.001 |
| **Lipids** | -7.8 (-8.8, -6.8) | -10.7 (-14.6, -6.7) | -12.5 (-17.5, -7.6) | -14.6 (-18.6, -10.5) | -7.8 (-14.8, -0.8) | 0.002 |
| **Blood glucose** | +2.3 (1.3, 3.3) | +2.1 (-1.4, 5.6) | +0.9 (-3.5, 5.2) | +0.5 (-4.3, 5.3) | -3.1 (-10.6, 4.4) | 0.487 |
| **Diet** | -1.3 (-2.6, -0.1) | -0.8 (-5.1, 3.5) | -2.8 (-8.0, 2.4) | +1.0 (-3.8, 5.8) | -2.8 (-11.9, 6.4) | 0.864 |
| **Sleep** | -0.4 (-1.6, 0.7) | -3.9 (-8.3, 0.5) | -1.6 (-6.6, 3.5) | -5.5 (-10.1, -0.9) | -6.3 (-15.2, 2.5) | 0.074 |

<sup>1</sup>Values are mean change (95% CI) in LE8 score from the first trimester to 2–7-year postpartum assessment. Positive values indicate higher and negative values indicate lower LE8 scores at follow-up.
<sup>2</sup>Includes preeclampsia with severe features or eclampsia
<sup>3</sup>Includes chronic hypertension with superimposed preeclampsia

Although overall LE8 changed little, individual component scores changed in opposite directions. In all groups except those with chronic hypertension, physical activity and nicotine exposure scores significantly improved, while BMI and blood pressure scores declined. Lipid scores worsened significantly in all groups, including those with chronic hypertension. Changes in blood pressure and lipid scores differed across groups (P=0.001 and P=0.002, respectively) (Table 3).

Among the 1,738 participants with all 8 LE8 components at both visits (**Table S7**), the direction of change in overall LE8 and in BMI, blood pressure, and lipid scores was similar. However, the declines in overall LE8 (−1.7; 95% CI −4.8 to 1.3) and the blood pressure component LE8 score (−2.1; 95% CI −10.0 to 5.8) with preeclampsia with severe features were no longer statistically significant.

## DISCUSSION

In this nuMoM2b HHS cohort, LE8 scores in both the first trimester and 2 to 7 years after first birth were lower among those who developed HDP than among those with normotensive pregnancies. Scores were lowest among those with chronic hypertension or with preeclampsia with severe features. Overall LE8 changed little between these time points, reflecting both improvements in health behaviors and worsening in BMI, blood pressure, and lipid scores. Together, these findings indicate that differences in cardiovascular health across HDP subtypes are present by early pregnancy and persist years after delivery, and that the overall LE8 score may not capture postpartum deterioration of cardiovascular health.

### LE8 Score Differences Across HDP Subtypes

LE8 score differences, particularly of blood pressure and BMI component scores, across HDP subtypes were already present in early pregnancy, suggesting that much of the cardiovascular risk associated with HDP reflects health status before pregnancy. In a Norwegian population-based cohort (the Trøndelag Health Study [HUNT]), individuals who developed preeclampsia had higher BMI, blood pressure, and lipids before conception, and adjustment for pre-pregnancy values attenuated postpartum differences in BMI by more than 65% and in blood pressure by approximately 50%.^21,22^ Prior nuMoM2b HHS data showed that early-pregnancy obesity was strongly associated with postpartum hypertension, with HDP mediating only 13% of that association.^23^ Together, these findings suggest that cardiovascular risk after HDP may reflect, in part, adiposity and blood pressure levels evident early in pregnancy.

Compared with those without HDP, adjusted LE8 scores at the HHS visit ranged from 5.2 points lower among those with gestational hypertension to 16.4 points lower among those with chronic hypertension. In a prior study, each 10-point higher LE8 score was associated with a 22-40% lower risk of incident CVD in pooled US cohorts.^9^ Prior nuMoM2b data further showed that better first-trimester cardiovascular health was associated with a 53-74% lower risk of HDP compared with worse cardiovascular health, independent of genetic risk.^24^ Individuals with HDP also develop chronic hypertension, hypercholesterolemia, and type 2 diabetes at higher rates than those with normotensive pregnancies.^25^ Differences of this magnitude highlight the importance of preconception health; whether cardiovascular health can be meaningfully improved during pregnancy remains uncertain and requires further study.^26^

Chronic hypertension differs from the other HDP subtypes in that it is present at the first-trimester assessment, so its association with first-trimester LE8 is concurrent and partly definitional, because elevated or treated blood pressure lowers the blood pressure component score. In contrast, among those who developed gestational hypertension or preeclampsia, lower LE8 scores preceded diagnosis.

### Longitudinal Change in LE8 Score Within Each HDP Phenotype Group

Overall LE8 changed by no more than 2.1 points in any group. Individual components, however, changed in inconsistent directions: physical activity and nicotine exposure scores improved, while BMI, blood pressure, and lipid scores declined. Although some of these changes may reflect lower physical activity and blood pressure in early pregnancy, such effects would be expected across all groups and would not explain differences between HDP subtypes.^27,28^ The improvement in nicotine exposure scores was unexpected given a systematic review showing high rates of smoking relapse after delivery; however, population data from Allen et al. show that smoking prevalence 1 year postpartum remains below pre-pregnancy levels.^29,30^

Blood pressure scores were worst among those with chronic hypertension or with preeclampsia with severe features at both visits. After preeclampsia with severe features, lower blood pressure scores years after delivery are consistent with prior evidence of earlier progression to chronic hypertension after HDP and support targeted postpartum blood pressure monitoring in this group.^7,22,25^ Lipid scores declined across all HDP subtypes, with the greatest drop in the preeclampsia with severe features group in the primary analysis. Because the LE8 lipid component is based on non-HDL cholesterol, which includes cholesterol carried in triglyceride-rich lipoproteins, these declines may partly reflect concurrent weight gain, consistent with the declines in BMI scores; triglycerides were not examined separately. Comprehensively evaluating each component after HDP, rather than the composite alone, may therefore better guide personalized risk-reduction interventions.

### Strengths and Limitations

This study has strengths and limitations. Strengths include a large, multicenter, prospectively followed cohort with HDP subtypes classified by medical record abstraction, and assessment of cardiovascular health a median of 3.1 years after delivery, when pregnancy-related physiologic changes have resolved. However, cardiovascular health was assessed at only two time points, so the trajectory of change after delivery cannot be fully characterized. Follow-up time also varied, which may have introduced bias if time since delivery, or intervening pregnancies, differed across HDP subtypes, although median time to follow-up was similar across groups and was included in postpartum models. More than half of potentially eligible participants were excluded because they did not attend the HHS visit or lacked sufficient LE8 data, raising the possibility of selection bias. Included and excluded participants had a similar distribution of HDP subtypes, but included participants had higher first-trimester LE8 scores. The analytic cohort may therefore be healthier than the full nuMoM2b population, which may limit generalizability, although the proportion of participants with HDP (18.1%) was similar to US national estimates.^1^

Furthermore, participants were required to have the same 6 or more of 8 components at both visits. A sensitivity analysis restricted to participants with all eight components at both visits showed the same direction of change in overall LE8 and in BMI, blood pressure, and lipid scores. Between-group differences in blood pressure and lipid score changes were smaller and no longer statistically significant, which may partly reflect the smaller sample (n = 1,738, including 88 participants with preeclampsia with severe features); these subtype-specific differences warrant confirmation in larger cohorts. Finally, as an observational study, these findings are subject to residual confounding, and associations between HDP phenotype and LE8 should not be interpreted as causal.

## Conclusions

In this cohort, first-trimester LE8 scores were lower among individuals who developed gestational hypertension or preeclampsia with severe features, and lowest among those who entered pregnancy with chronic hypertension, compared with those with normotensive pregnancies. These differences persisted 2-7 years after delivery. Although overall LE8 changed little over this interval, blood pressure and lipid scores worsened, with larger declines after preeclampsia with severe features and the lowest blood pressure scores among those with chronic hypertension. Cardiovascular health assessment and interventions in the preconception and inter-conception periods, as well as targeted blood pressure and lipid management after delivery, may help address persistent CVD risk.

## ARTICLE INFORMATION

### Disclaimer

The views expressed in this article are those of the authors and do not necessarily represent the views of the NHLBI, the NIH, the US Department of Health and Human Services, or the US Government.

## Supplemental Material

Data S1, Table S1-S7

## Nonstandard Abbreviations and Acronyms

HDP: hypertensive disorders of pregnancy
HHS: Heart Health Study
LE8: Life’s Essential 8
nuMoM2b: Nulliparous Pregnancy Outcomes Study: Monitoring Mothers-to-Be

